# Prognostic validation of the AI-based Stratipath Breast medical device in a North American case series

**DOI:** 10.64898/2026.12.27.26371343

**Authors:** K. Ledesma Eriksson, S. Robertson, Y. Wang, A. Sharma, J. Hartman, M. Rantalainen, Z. Li

## Abstract

Gene expression assays guide adjuvant chemotherapy decisions in oestrogen receptor positive HER2-negative (ER+/HER2-) early breast cancer but are costly and not available to all eligible patients. Stratipath Breast (Stratipath AB, Stockholm, Sweden) is a CE-IVDR marked medical device for AI-based risk stratification from routine hematoxylin and eosin (H&E)-stained histopathology whole slide images (WSIs). In this retrospective study we evaluate the prognostic performance of Stratipath Breast in a US-based breast cancer case series.

This retrospective study included 362 patients with ER+/HER2- breast cancer diagnosed at Ohio State University Wexner Medical Center, all tested with Oncotype DX. One H&E whole slide image (WSI) per patient was analysed with Stratipath Breast. The primary endpoint was breast cancer recurrence-free interval (BCRFI): time from diagnosis to locoregional invasive recurrence or distant recurrence. Stratipath Breast risk category (high vs low) and Oncotype DX (RS >25 vs 0-25) were evaluated with the Kaplan Meier estimator and Cox proportional hazards regression adjusted for age, tumour size, lymph node status and histological grade.

During a median follow-up of 8.4 years, 58 patients had a recurrence. 154 patients (43%) were classified as Stratipath Breast high risk. BCRFI differed between the risk categories (log-rank p=0.0080). The recurrence-free probability at 10 years was 68.7% (95% CI 57.4-77.6) for patients classified as Stratipath Breast high risk and 85.3% (95% CI 77.8-90.4) in the low risk category. The adjusted hazard ratio for Stratipath Breast high risk was 2.25 (95% CI 1.20-4.23, p=0.011) compared to the low risk category. For Oncotype DX it was 1.54 (95% CI 0.78-3.05, p=0.213).

In this US case series of ER+/HER2- early breast cancer, Stratipath Breast risk category was associated with recurrence independently of routine clinicopathological factors.

## Introduction

Oestrogen receptor (ER) positive and human epidermal growth factor receptor 2 (HER2) negative breast cancer is the most common type of breast cancer accounting for more than 70% of breast cancer cases.^1^ Endocrine therapy remains the standard adjuvant treatment for ER+/HER2- patients, reducing the overall risk of recurrence and improving overall survival.^2^ However, ER+/HER2- breast cancer is a heterogeneous disease, including low risk patients with good prognosis if found at an early stage, as well as patients with high risk of relapse or death from the disease.^3^ For patients with a higher risk of recurrence, additional treatment with chemotherapy or targeted therapy may be considered in relation to the risk for side-effects from treatment. To identify candidates for escalated therapy, clinicopathological and biological risk factors such as lymph node status, tumour size, immunohistochemical assessment (ER, PR, HER2, Ki-67) and Nottingham histological grade (NHG) are considered in addition to patient risk stratification tools using for example multigene assays.^4^

Several gene expression-based assays have been developed to assess the risk of recurrence among ER+/HER2- breast cancer patients, including MammaPrint (Agendia, Amsterdam, The Netherlands), Prosigna (Veracyte, South San Francisco, CA, USA), EndoPredict (Eurobio Scientific, Les Ulis, France), and Oncotype DX (Exact Sciences Corporation, Madison, WI, USA). According to the ESMO guidelines, gene expression assays can be used to guide adjuvant chemotherapy decisions after consideration of clinical and pathological factors for hormone receptor positive and HER2 negative early stage breast cancers.^4^ Gene expression-based tests use formalin fixed paraffin embedded (FFPE) tumour tissue for analysis, and for some assays samples have to be sent to the manufacturer’s central laboratory, resulting in lead times of up to several weeks from test order to analysis results.^5,6^ Furthermore, gene expression analysis remains expensive^7^ and not available to all eligible breast cancer patients^8,9^ depending on local and national adaptation of such tests as well as differences in reimbursements.

Artificial Intelligence (AI)-based prognostic risk stratification methodologies have recently been demonstrated in several cancer types by analysing routine stained histopathology whole slide images (WSIs),^10–13^ offering a more accessible and scalable alternative to multigene assays for risk stratification. Stratipath Breast (Stratipath AB, Stockholm, Sweden) is a CE-IVDR marked medical device providing AI-based risk stratification of early-stage breast tumours from routine hematoxylin and eosin (H&E)-stained histopathology slides. Stratipath Breast analysis takes an H&E stained WSI as input and provides: a risk category stratifying the patient into low risk or high risk, a risk score between 0-100 that represents the risk score percentile in a population-representative reference material, as well as a risk group (1-5).

Stratipath Breast, previously validated in European study populations,^14,15^ is in this retrospective study evaluated for risk stratification of ER+/HER2- early stage breast cancer patients in a US-based real-world clinical case series from the Ohio State University Wexner Medical Center, Ohio, USA.

## Material and methods

### Study materials

The study includes 445 patients in a retrospective US-based breast cancer case series of primary breast cancers diagnosed at the Ohio State University Wexner Medical Center, Ohio, USA, between 2011 and 2016. After exclusion for missing or inconsistent data, patients used for Stratipath Breast system setup procedure, quality control, and ER negative patients, 362 ER+/HER2- early breast cancer patients remained (Fig. 1). None of the patients included in the study had received neoadjuvant treatment. Patients were followed from primary breast cancer diagnosis, with a median follow-up of 8.4 years (reverse Kaplan Meier method). One H&E stained WSI of surgically resected material, formalin fixed and paraffin embedded, from the primary tumour was available for each patient. Slides were digitised on the KF-PRO-120 digital slide scanner (KFBio) at 40x magnification. WSIs were analysed with Stratipath Breast (version 1.8.0), and Stratipath Breast risk categories (low, high) were used for risk stratification. The system setup procedure, ensuring compatibility with laboratory and scanner, was performed on 45 WSIs which were excluded from all downstream analyses.

**Figure 1.**
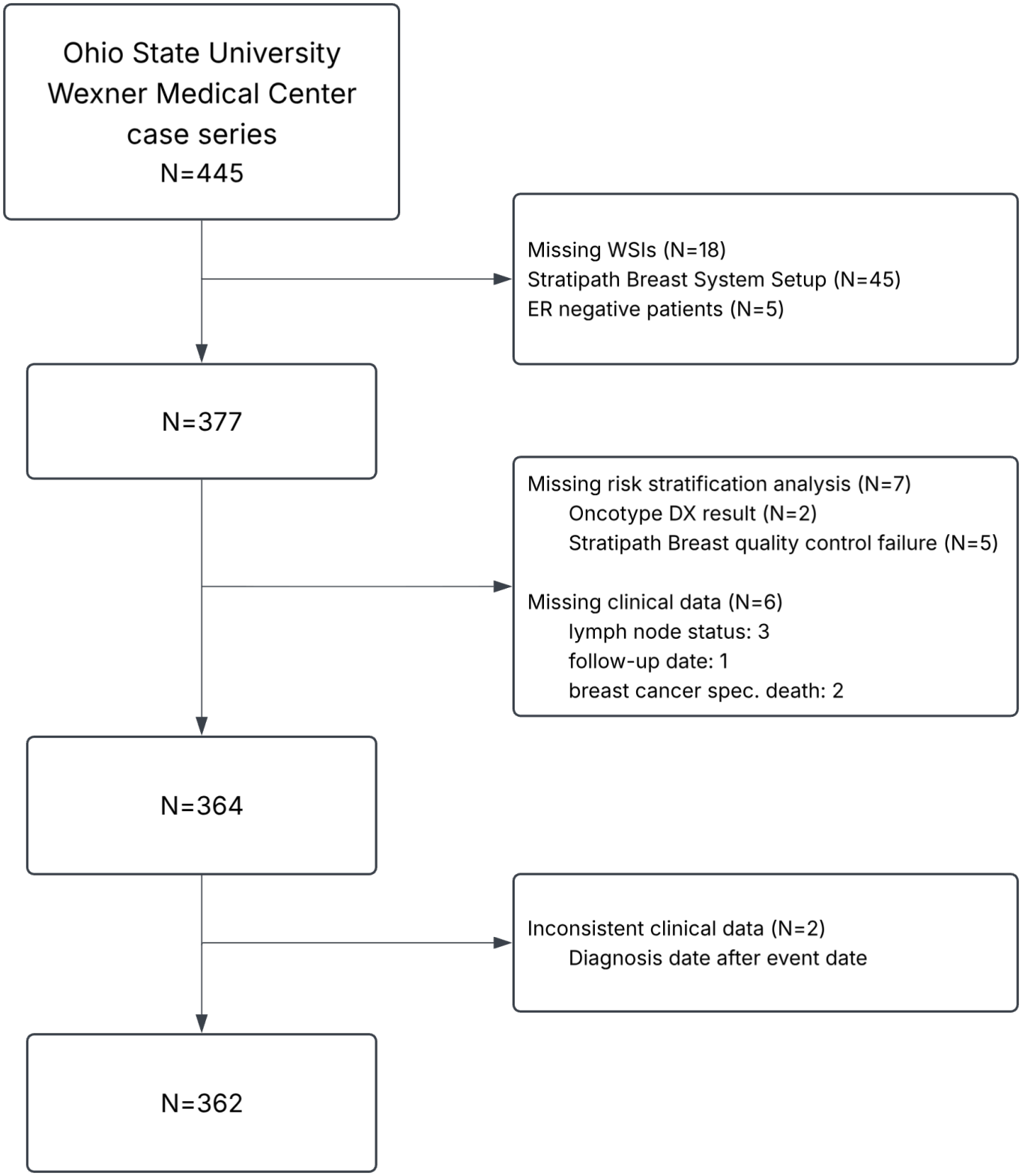
Flowchart of exclusions on patient level in the study material.

Recurrence score (RS) from Oncotype DX analysis was available for all patients included in the study. Binary risk classification by Oncotype DX was defined as Oncotype DX binary low: RS 0-25 and Oncotype DX binary high: RS >25.

### Statistical analysis

The prognostic performance of binary risk stratification by Stratipath Breast risk categories was evaluated alongside stratification by Oncotype DX binary. Time-to-event analyses were performed using breast cancer recurrence-free interval (BCRFI) as the primary endpoint of interest, defined as locoregional invasive recurrence or distant recurrence. Follow-up was defined as days from primary breast cancer diagnosis to event or censoring at death without recurrence or end of follow-up. The recurrence-free probability in the high and low risk strata was estimated using the Kaplan Meier (KM) estimator, and the strata were compared with the log-rank test. The recurrence-free probability at 5 and 10 years after diagnosis was estimated from the KM estimator.

The proportional hazards assumption was assessed for each covariate and globally in every Cox model, using the Grambsch-Therneau test based on scaled Schoenfeld residuals.^16^ The prognostic value of the binary risk stratification by Stratipath Breast and Oncotype DX binary was evaluated using univariable and multivariable Cox proportional hazards (PH) regression, the latter adjusting for known clinicopathological risk factors: age at diagnosis (continuous covariate in years), lymph node status (categorical covariate for metastasis in regional lymph nodes, negative: pN0, positive: pN1-3), Nottingham Histological Grade (NHG) (categorical covariate: 1,2,3), tumour size (categorical covariate: ≤20mm, >20mm). Hazard ratios are reported with 95% confidence intervals (CI) and Wald test p-values. Hazard ratios for risk categories of Stratipath Breast from multivariable Cox PH regression adjusting for the clinicopathological covariates were assessed and are presented alongside the hazard ratios for Oncotype DX binary risk stratification.

All tests were two-sided, and p-values below 0.05 were considered statistically significant. All analyses were performed in Python (version 3.8) using lifelines package (version 0.27.4).^17^

## Results

After exclusions, 362 patients were included in the analyses (Fig. 1). The median age at diagnosis was 58 years (range 31–84), 166 patients (46%) had lymph node-positive disease, 123 (34%) had tumours larger than 20 mm, and 96 (27%), 206 (57%) and 60 (17%) had NHG 1, 2 and 3 tumours, respectively (Table 1). Stratipath Breast classified 154 patients (43%) as high risk and 208 (57%) as low risk. Oncotype DX RS was above 25 in 52 patients (14%).

**Table 1.** Characteristics of the study population.

| **Characteristic** | **All patients** | **Stratipath Breast Risk Category** |  | **Oncotype DX Binary** |  |
|  | (N=362) | high<br>(N=154) | low<br>(N=208) | high<br>(N=52) | low<br>(N=310) |
|---|---|---|---|---|---|
| **Age (yr)**<br>median (range) | 58 (31–84) | 58 (31–84) | 59 (33–81) | 57 (31–79) | 59 (32–84) |
| **Age ≤50 yr**<br>no. (%) | 87 (24) | 42 (27) | 45 (22) | 16 (31) | 71 (23) |
| **Lymph node positive (pN1-pN3)**<br>no. (%) | 166 (46) | 62 (40) | 104 (50) | 18 (35) | 148 (48) |
| **Lymph node status**<br>no. (%) |  |  |  |  |  |
| pN0 | 196 (54) | 92 (60) | 104 (50) | 34 (65) | 162 (52) |
| pN1 | 115 (32) | 53 (34) | 62 (30) | 15 (29) | 100 (32) |
| pN2 | 43 (12) | 7 (5) | 36 (17) | 3 (6) | 40 (13) |
| pN3 | 8 (2) | 2 (1) | 6 (3) | 0 (0) | 8 (3) |
| **Tumour size >20mm**<br>no. (%) | 123 (34) | 48 (31) | 75 (36) | 19 (37) | 104 (34) |
| **Tumour size (cm)** |  |  |  |  |  |
| Median (IQR) | 1.6 (1.2–2.3) | 1.6 (1.2–2.2) | 1.6 (1.2–2.4) | 1.8 (1.2–2.4) | 1.6 (1.2–2.3) |
| Mean ± SD | 1.9 ± 1.2 | 1.8 ± 1.0 | 2.0 ± 1.2 | 1.9 ± 0.8 | 1.9 ± 1.2 |
| **Histological grade**<br>no. (%) |  |  |  |  |  |
| 1 | 96 (27) | 10 (6) | 86 (41) | 2 (4) | 94 (30) |
| 2 | 206 (57) | 89 (58) | 117 (56) | 26 (50) | 180 (58) |
| 3 | 60 (17) | 55 (36) | 5 (2) | 24 (46) | 36 (12) |
| **Progesterone-receptor expression**<br>no./total no. (%) |  |  |  |  |  |
| Negative | 51/355 (14) | 32/154 (21) | 19/201 (9) | 27/52 (52) | 24/303 (8) |
| Positive | 304/355 (86) | 122/154 (79) | 182/201 (91) | 25/52 (48) | 279/303 (92) |

Kaplan Meier analysis showed a significant difference in BCRFI between Stratipath Breast risk categories (log-rank p=0.0080; 58 events, 23 in the low-risk and 35 in the high-risk category, Fig. 2a). Patients classified as Stratipath Breast high risk had a lower recurrence-free probability than those classified as low risk at 5 years after diagnosis: 87.8% [95% CI 81.3-92.1] for high risk group versus 93.9% [95% CI 89.5-96.5] for low risk group (p=0.0496), and at 10 years after diagnosis: 68.7% [95% CI 57.4-77.6] versus 85.3% [95% CI 77.8-90.4] (p=0.0049) (Fig. 2b). The corresponding analysis for Oncotype DX binary risk categories showed no significant difference in BCRFI (log-rank p=0.1069; 58 events, 45 in the low-risk and 13 in the high-risk category, Fig. 2c). The recurrence-free probability at 5 years after diagnosis was 89.7% [95% CI 77.0-95.6] for Oncotype DX high versus 91.6% [95% CI 87.8-94.2] for Oncotype DX low (p=0.6728), and at 10 years after diagnosis 64.0% [95% CI 43.4-78.8] versus 80.5% [95% CI 73.7-85.7] (p=0.0478) (Fig. 2d).

**Figure 2.**
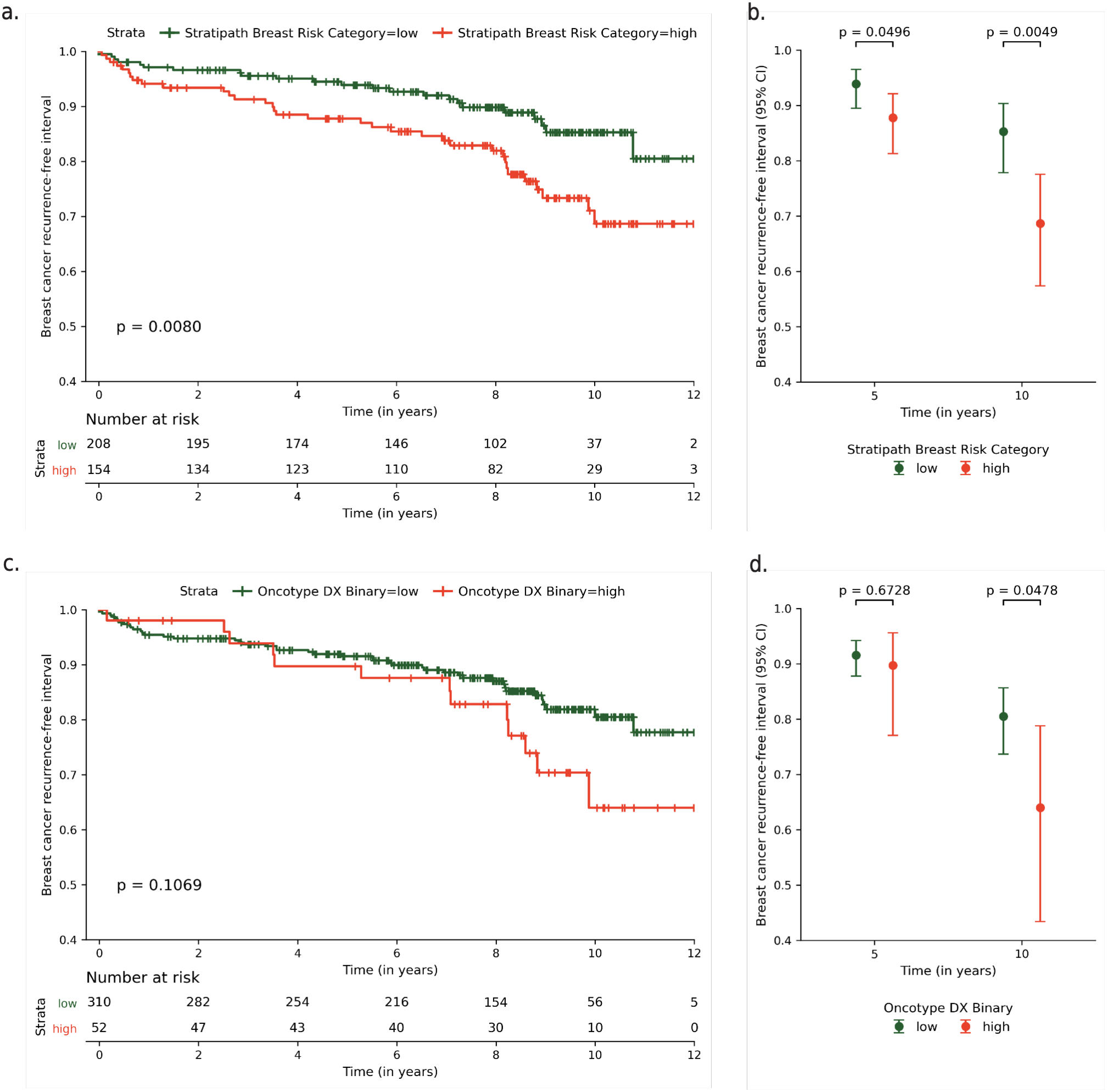
Prognostic stratification of patients by Stratipath Breast (risk categories low vs high) and Oncotype DX (binary stratification low: RS≤25 vs high: RS>25). (**a, c**) Kaplan Meier (KM) curves for breast cancer recurrence-free interval (BCRFI) stratified by Stratipath Breast risk categories (a) and Oncotype DX binary (c), with log-rank p-values. (**b, d**) Recurrence-free probability from KM estimates for endpoint BCRFI at 5 years and 10 years stratified by Stratipath Breast risk categories (b) and Oncotype DX binary (d), with 95% confidence interval (CI) and p-values for difference between strata at each time point.

No evidence of non-proportional hazards was found in any Cox model (all p>0.20). In univariable Cox PH regression, Stratipath Breast high risk cases had a hazard ratio (HR) of 2.02 (95% CI 1.19-3.42, p=0.009) compared to cases assigned as Stratipath Breast low risk (Fig. 3a). Multivariable Cox PH, adjusting for known clinicopathological risk factors, showed that Stratipath Breast high risk cases had a HR of 2.25 (95% CI 1.20-4.23, p=0.011) compared to cases assigned as Stratipath Breast low risk (Fig. 3b). Oncotype DX was not significantly associated with BCRFI in univariable (HR 1.66, 95% CI 0.89-3.07, p=0.111) or multivariable analysis (HR 1.54, 95% CI 0.78-3.05, p=0.213) (Fig. 4).

**Figure 3.**
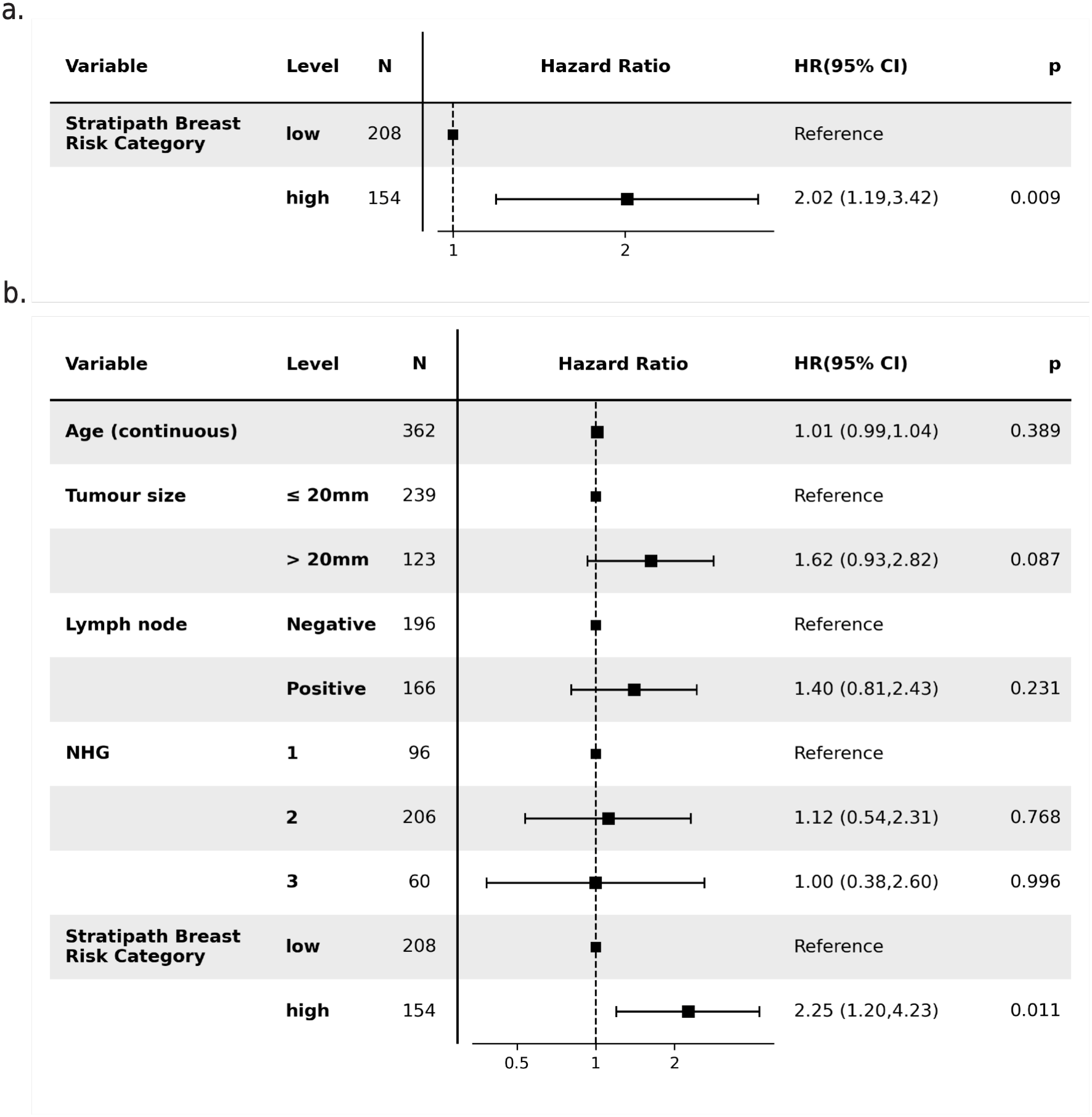
Forest plot of Cox proportional hazards regression for Stratipath Breast risk categories (low, high) using endpoint breast cancer recurrence-free interval (BCRFI): **(a)** Univariable model, **(b)** multivariable model adjusted for age, tumour size, Nottingham histological grade (NHG), and lymph node status.

**Figure 4.**
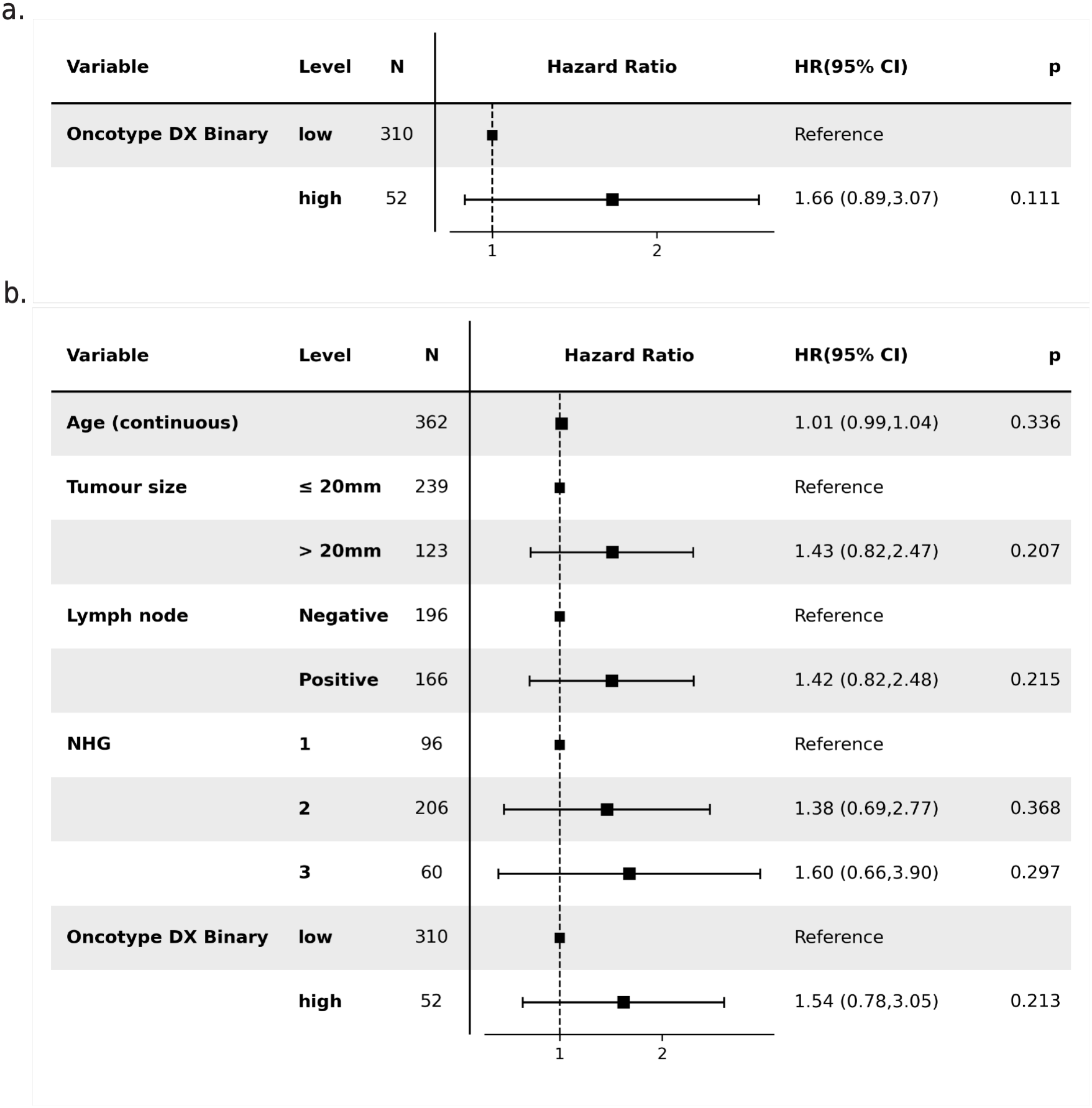
Forest plot of Cox proportional hazards regression for Oncotype DX binary risk categories (low: RS≤25, high: RS>25) using endpoint breast cancer recurrence-free interval (BCRFI): **(a)** Univariable model, **(b)** multivariable model adjusted for age, tumour size, Nottingham histological grade (NHG), and lymph node status.

None of the clinicopathological covariates was significantly associated with BCRFI in either multivariable model (Fig. 3b and 4b).

## Discussion

In this study we evaluated the prognostic performance of the CE-IVDR marked medical device Stratipath Breast in a real-world clinical case series of ER+/HER2- early breast cancer from the Ohio State University Wexner Medical Center in Ohio, USA. Among 362 patients with a median follow-up of 8.4 years and 58 recurrence events, patients classified as Stratipath Breast high risk had a significantly shorter BCRFI than patients classified as low risk, with an estimated recurrence-free probability at 10 years of 68.7% compared to 85.3% for Stratipath Breast low risk. The association remained after adjustment for age, tumour size, lymph node status and histological grade in multivariable Cox PH regression (HR 2.25, 95% CI 1.20-4.23). Oncotype DX binary risk stratification showed an association with BCRFI in the same direction with adjusted HR 1.54 (95% CI 0.78-3.05) compared against Oncotype DX low, but was not statistically significant. To enable direct comparison Oncotype DX RS was classified in binary groups (RS 0-25, RS >25) instead of three-level risk categories (RS 0-10, RS 11-25, RS >25),^18^ which is in line with data showing the outcomes for patients with low/intermediate (RS 0-25) versus high risk (RS >25) and used in practice for potential benefit of adjuvant chemotherapy.

The results from prognostic risk stratification by Stratipath Breast in this clinical case series are consistent with previous validations of the medical device. In two Swedish cohorts including 2719 patients, the adjusted HR for progression-free survival among ER+/HER2- patients was 2.76 (95% CI 1.63-4.66).^15^ In 2466 postmenopausal patients from the Danish Breast Cancer Group with ER+/HER2- breast cancer, who received endocrine therapy without chemotherapy, the adjusted HR during the first five years after surgery was 2.01 (95% CI 1.49-2.71) for distant recurrence (distant metastases or death from breast cancer) and 1.91 (95% CI 1.49-2.44) for any recurrence or breast cancer-specific death.^19^ In 5519 patients from the TAILORx trial,^20^ the Stratipath Breast high risk category was associated with recurrence-free interval (locoregional or distant recurrence; HR 1.54, 95% CI 1.29-1.84) and distant recurrence-free interval (distant recurrence; HR 1.61, 95% CI 1.30-1.99) adjusting for clinical factors and Oncotype DX RS.^21^ The size of the estimates should not be compared directly since the studies differ in population, endpoint, statistical model, covariate adjustment and treatment.

Stratipath Breast analyses are performed directly on the routine H&E-stained slide, which is available at the time of diagnosis, needing no additional tissue sample nor clinicopathological information, and does not add any further lead times in shipping or sample processing at an external laboratory. AI-based risk stratification based on histopathology slides therefore has the potential to shorten lead times so that decision support information is available already at the multidisciplinary conference. Providing a more cost-effective alternative to gene expression assays, AI-based risk stratification using histopathology images also enables additional decision support for patients who do not currently have access to molecular testing.

The study has several limitations. The number of events (N = 58) is lower than the approximately 70 events needed for 80% statistical power to detect a hazard ratio of 2. This also limits the possibility of further subgroup analyses. Information regarding patients’ adjuvant treatment was not available for this study. Oncotype DX results were available and used to inform treatment decisions in clinical routine. Since Oncotype DX high-risk patients were more likely to have received chemotherapy, the association between Oncotype DX binary risk categories and BCRFI is expected to be attenuated.

## Conclusion

In this US-based real-world case series of ER+/HER2- early breast cancer, Stratipath Breast risk category was found to be an independent prognostic factor for breast cancer recurrence, consistent with previous validation studies. The study supports AI-based risk stratification from routine H&E histopathology whole slide images as prognostic decision support.

## Data availability statement

Due to local data protection legislation, data cannot be made public since it contains sensitive patient information.

## Author contributions

MR, SR, JH and ZL performed study concept and design. KLE, YW and AS provided Stratipath analysis. ZL contributed study data (image and clinical data). KLE performed the statistical analyses. KLE drafted the manuscript, and all authors critically revised it. JH and MR supervised the study and provided resources. All authors approved the final manuscript version.

## Ethical considerations

The study was performed in accordance with the principles of the Declaration of Helsinki. Ethical approval was obtained from the WCG Institutional Review Board in the United States, which granted a waiver of informed consent, as well as the Swedish Ethical Review Authority. The requirement for written informed consent was waived.

## References

1. Howlader, N. et al. US incidence of breast cancer subtypes defined by joint hormone receptor and HER2 status. J. Natl. Cancer Inst. 106, dju055 (2014).

2. Early Breast Cancer Trialists’ Collaborative Group (EBCTCG). Aromatase inhibitors versus tamoxifen in premenopausal women with oestrogen receptor-positive early-stage breast cancer treated with ovarian suppression: a patient-level meta-analysis of 7030 women from four randomised trials. Lancet Oncol. 23, 382–392 (2022).

3. Pan, H. et al. 20-year risks of breast-cancer recurrence after stopping endocrine therapy at 5 years. N. Engl. J. Med. 377, 1836–1846 (2017).

4. Loibl, S. et al. Early breast cancer: ESMO Clinical Practice Guideline for diagnosis, treatment and follow-up. Ann. Oncol. 35, 159–182 (2024).

5. Mäenpää, N. et al. Real-world implementation and cost impact analysis of Oncotype DX testing in early-stage breast cancer. PLoS One 21, e0353941 (2026).

6. Tumour Profiling Tests to Guide Adjuvant Chemotherapy Decisions in Early Breast Cancer. https://www.nice.org.uk/guidance/HTG719/chapter/1-recommendations (2024).

7. Harnan, S. et al. Tumour profiling tests to guide adjuvant chemotherapy decisions in early breast cancer: a systematic review and economic analysis. Health Technol. Assess. 23, 1–328 (2019).

8. Bonci, E.-A. et al. Availability and public reimbursement of early breast cancer care across European expert centres: a PORTRAIT from an EUSOMA initiative. Breast 89, 104859 (2026).

9. Curigliano, G. et al. PROCURE European consensus on breast cancer multigene signatures in early breast cancer management. NPJ Breast Cancer 9, 8 (2023).

10. Bera, K., Schalper, K. A., Rimm, D. L., Velcheti, V. & Madabhushi, A. Artificial intelligence in digital pathology - new tools for diagnosis and precision oncology. Nat. Rev. Clin. Oncol. 16, 703–715 (2019).

11. Skrede, O.-J. et al. Deep learning for prediction of colorectal cancer outcome: a discovery and validation study. Lancet 395, 350–360 (2020).

12. Amgad, M. et al. A population-level digital histologic biomarker for enhanced prognosis of invasive breast cancer. Nat. Med. 30, 85–97 (2024).

13. Wang, Y. et al. Improved breast cancer histological grading using deep learning. Ann. Oncol. 33, 89–98 (2022).

14. Wang, Y. et al. Clinical evaluation of deep learning-based risk profiling in breast cancer histopathology and comparison to an established multigene assay. Breast Cancer Res. Treat. 206, 163–175 (2024).

15. Sharma, A. et al. Validation of an AI-based solution for breast cancer risk stratification using routine digital histopathology images. Breast Cancer Res. 26, 123 (2024).

16. Grambsch, P. M. & Therneau, T. M. Proportional Hazards Tests and Diagnostics Based on Weighted Residuals. vol. 81 515–526 (Biometrika, 1994).

17. Davidson-Pilon, C. lifelines: survival analysis in Python. J. Open Source Softw. 4, 1317 (2019).

18. Sparano, J. A. et al. Prospective validation of a 21-gene expression assay in breast cancer. N. Engl. J. Med. 373, 2005–2014 (2015).

19. Pouplier, S. S. et al. Validation of a deep learning-based AI model for breast cancer risk stratification in postmenopausal ER+/HER2-breast cancer patients. Breast 85, 104671 (2026).

20. Sparano, J. A. et al. Adjuvant chemotherapy guided by a 21-gene expression assay in breast cancer. N. Engl. J. Med. 379, 111–121 (2018).

21. Hartman, J. et al. Prognostic validation of artificial intelligence (AI)–based Stratipath breast risk stratification in TAILORx. J. Clin. Oncol. 44, 555–555 (2026).

